# Assessing the feasibility of pooled vaccine procurement to improve vaccine affordability and security in ASEAN

**DOI:** 10.64898/2026.12.16.26370691

**Authors:** Jung-Seok Lee, Sajan Gunarathna, Florian Marks, Jerome H. Kim, In-Kyu Yoon

**Affiliations:** International Vaccine Institute, Seoul, Republic of Korea; Cambridge Institute of Therapeutic Immunology and Infectious Disease, University of Cambridge School of Clinical Medicine, Cambridge, England, UK; Madagascar Institute for Vaccine Research, University of Antananarivo, Antananarivo, Antananarivo Province, Madagascar; Heidelberg Institute of Global Health (HIGH), Universitatsklinikum Heidelberg, Heidelberg, Baden-Württemberg, Germany; The Hong Kong Jockey Club Global Health Institute, Hong Kong Special Administrative Region, Hong Kong, China; College of Natural Sciences, Seoul National University, Seoul, Republic of Korea

## Abstract

Despite demonstrated benefits of pooled vaccine procurement in other regional mechanisms, including the PAHO Revolving Fund, ASEAN has not yet established a comparable platform which could improve vaccine affordability, price transparency, and supply security. The suitability of pooled vaccine procurement for ASEAN Member States was assessed by integrating immunization schedule mapping, a quantitative scoring framework, procurement price comparison, and demand forecasting models. PCV, HPV vaccine, pentavalent/hexavalent DTP-containing combination vaccines, and seasonal influenza vaccine emerged as the most suitable candidates, reflecting broad regional relevance, recurring demand, higher procurement value, and potential market-shaping benefits. Substantial recurring demand was projected for infant and older-adult programs, while time-limited surge demand was projected for HPV catch-up vaccination. Demand was sensitive to coverage and wastage rates, particularly for recurring influenza and pentavalent/hexavalent programs. ASEAN pooled procurement should therefore be advanced through phased, vaccine-specific models combining demand consolidation, price benchmarking, regulatory coordination, and flexible country participation.

## Background

Ensuring timely and affordable access to quality-assured vaccines remains a central challenge for immunization programs. This is because vaccine procurement is not merely a transactional purchasing function; it is a strategic component of immunization systems that shapes affordability, supply continuity, market competition, and the pace at which new vaccines can be introduced. Pooled procurement has been increasingly recognized as a practical mechanism to improve vaccine affordability, supply security, and equitable access, particularly where countries procure relatively small volumes or face fragmented market power. By consolidating demand across countries, pooled procurement can create larger and more predictable purchase volumes, strengthening bargaining power with manufacturers and enabling more competitive prices through economies of scale ^1^. This is especially relevant for newer or higher-cost vaccines, for which affordability can delay introduction or limit scale-up in national immunization programs. Evidence from established pooled procurement mechanisms, including UNICEF procurement services and the Pan American Health Organization (PAHO) Revolving Fund, suggests that consolidated purchasing can support access to quality-assured vaccines at more competitive and transparent prices while providing a more predictable demand signal to manufacturers ^2-6^.

The Association of Southeast Asian Nations (ASEAN) is a regional intergovernmental organization established in 1967 and currently comprises Brunei Darussalam, Cambodia, Indonesia, Lao PDR, Malaysia, Myanmar, the Philippines, Singapore, Thailand, Timor-Leste, and Vietnam, representing a heterogeneous regional market with substantial differences in population size, income level, health-system capacity, and immunization financing ^7,8^. The region faces a complex and evolving health agenda, including persistent vaccine-preventable diseases, recurrent outbreaks, emerging and re-emerging infectious diseases, population mobility, rapid urbanization, climate-related health risks, and marked inequities in access to essential health services. Although childhood immunization programs have achieved substantial progress in many countries, coverage gaps, delayed introduction of newer vaccines, subnational disparities, and vulnerability to supply disruptions continue to challenge the goal of equitable and resilient immunization across the region ^7-12^.

Pooled procurement is particularly relevant for ASEAN Member States, where national immunization schedules increasingly converge around several high-priority childhood and adolescent vaccines, yet countries differ substantially in market size, fiscal space, procurement capacity, and ability to negotiate favorable prices independently ^7-9^. For example, it could support smaller or lower-resource countries by reducing price disparities, facilitating shared price benchmarking, and enabling coordinated buffer stocks. For ASEAN, the potential value of pooled procurement extends beyond price reduction. A regional mechanism could improve demand forecasting, enable multi-year procurement planning, and provide manufacturers with clearer expectations regarding volume, timing, and delivery requirements. These objectives align with the ASEAN Vaccine Security and Self-Reliance agenda, which emphasizes timely, equitable, affordable, and quality-assured access to vaccines through strategic procurement, regional stockpiling, regulatory strengthening, and information sharing ^7-9,13,14^.

Despite the potential advantages of regional pooled procurement, its design requires a clear understanding of how vaccine programs currently differ across ASEAN Member States. Immunization schedules for the same vaccine often differ by target age group, dose number, timing, booster policy, risk-group eligibility, and implementation status, while publicly available information remains limited and fragmented to compare for some countries. To address these evidence gaps, the current study aimed to conduct a comprehensive landscape analysis of current immunization programs across ASEAN countries, develop a quantitative scoring framework to assess the feasibility of regional pooled procurement and identify vaccines most suitable for the ASEAN context, and estimate demand forecasts for selected vaccine candidates to inform the potential policy value of pooled vaccine procurement in the region.

## Methods

### Landscape analysis

The extracted schedule data were used to characterize cross-country variation in immunization programs across ASEAN and to identify areas of programmatic alignment relevant to regional pooled procurement ^15^. Vaccines were compared according to their inclusion in national schedules, target age or population group, dose requirements, timing of administration, booster recommendations, and whether they were implemented as routine, risk-based, geographically targeted, or catch-up interventions. This standardized review provided the empirical basis for assessing regional adoption, demand predictability, and schedule harmonization feasibility in the subsequent pooled-procurement suitability scoring framework.

### Feasibility assessment for pooled procurement through a quantitative scoring system

To identify vaccines with the greatest potential for harmonized procurement across ASEAN countries, a vaccine pooled-procurement suitability scoring framework was developed based on five criteria: (i) regional uptake and coverage across ASEAN countries, (ii) predictability and size of the target population, (iii) procurement cost and budget impact, (iv) feasibility of harmonized procurement and forecasting, and (v) potential benefit from pooled procurement. Each criterion was scored on a scale of 1–5, where higher scores indicated greater suitability for pooled procurement. A composite index was created by combining the five criteria using an equal-weighting scheme. Table 1 shows the rationale for indicator selection and the detailed scoring criteria. Scores for regional uptake, target population predictability, and harmonization feasibility were derived from the landscape analysis described above, which compared national immunization schedules in terms of vaccine inclusion across countries, target population alignment, and consistency of vaccination schedules. Procurement costs were assessed using publicly available vaccine procurement price information, including UNICEF vaccine pricing data where available ^16^, supplemented by evidence from the broader vaccine market (JE/LAJE ^17,18^, PPSV23 ^19^, and TCV ^20^). Recognizing that higher-cost vaccines may offer greater opportunities for collective price negotiation and financial savings through demand aggregation, higher scores were assigned to vaccines generally associated with higher procurement costs and greater affordability considerations. The indicator was intended to reflect the relative economic importance of vaccine procurement rather than estimate total program expenditure or expected savings from pooled procurement. Potential benefit from pooled procurement was evaluated based on expected gains in supply security, market-shaping potential, and the degree to which regional demand aggregation could strengthen bargaining power with manufacturers ^21-23^.

**Table 1.** Indicators for vaccine pooled-procurement suitability scoring framework.

| **Indicator** | **Rationale** | **Scoring (1–5)** |
|---|---|---|
| **1. Regional Adoption Across ASEAN** | Vaccines used by more ASEAN countries offer greater potential demand aggregation. | 1 = 1–2 countries; 2 = 3–4 countries; 3 = 5–6 countries; 4 = 7–9 countries; 5 = 10–11 countries |
| **2. Demand Predictability** | Stable and recurring demand facilitates pooled forecasting and contracting. | 1 = outbreak/risk-based only; 2 = limited target groups; 3 = recurring risk-group demand; 4 = annual cohort-based demand; 5 = large routine birth/adolescent cohorts |
| **3. Procurement Savings Potential (Unit Cost)** | High-cost vaccines create greater opportunities for collective price negotiation and budget savings. | 1 = very low-cost traditional EPI vaccine (< US\$3); 2 = low-moderate cost (US\$3–7); 3 = moderate-high cost (US\$7-15); 4 = high cost (US\$15–20); 5 = very high cost (> US\$20) |
| **4. Schedule Harmonization Feasibility** | Vaccines with similar target populations and schedules across countries are easier to procure jointly. | 1 = highly heterogeneous (>8 variants); 2 = substantial variation (7–8 variants); 3 = moderate variation (5–6 variants); 4 = good alignment (3–4 variants); 5 = broad regional alignment (1–2 variants) |
| **5. Pooled Procurement Benefit (Supply Security and Market-Shaping Potential)<sup>a</sup>** | Vaccines for which pooled procurement could improve supply reliability, affordability, negotiating leverage, forecast accuracy, and market sustainability. | 1 = minimal expected benefit; 2 = limited benefit; 3 = moderate benefit; 4 = substantial benefit; 5 = major benefit due to supply-security concerns, recurring demand, market concentration, or strong potential for regional demand aggregation. |

<sup>a</sup> Scoring criteria: 1. Minimal benefit (commodity vaccine, highly competitive and stable market, little expected improvement from pooled procurement), 2. Limited benefit (mature market, broad supplier availability, minimal evidence of supply constraints), 3. Moderate benefit (stable market, multiple suppliers, some benefit through regional purchasing), 4. Substantial benefit (moderate supplier concentration, important economies of scale, growing demand, some supply-security concerns), and 5. Major benefit (one or more of: historically constrained supply, limited global supplier base, significant supplier concentration, rapidly growing regional demand, important strategic market transition (e.g., introduction, scale-up, product switching), strong opportunity for long-term contracting or regional negotiation)

### Demand forecasts and sensitivity analyses

Demand forecasts were developed to estimate pooled procurement volumes using a standardized cohort-based approach. Country- and age-specific population denominators were obtained from United Nations population projection data using one-year cohort intervals^24^, and forecasts were generated for the next 30 years beginning in 2028. For each selected candidate, the relevant population denominator was harmonized according to the most comparable routine target group, including infant cohorts, adolescent female cohorts, and older adult cohorts, with dose requirements applied according to the corresponding routine or annual schedule. Country-specific base-case coverage proxies were then applied to estimate expected uptake, and base-case wastage assumptions were incorporated to convert vaccinated persons into procurement quantities. Forecast outputs were summarized as cumulative regional dose requirements and doses per 100,000 population to support comparison of aggregate market size and relative procurement intensity across countries and vaccine candidates. Doses per 100,000 population were calculated using total country population, rather than the vaccine-specific target population, as the denominator to enable comparison of relative operational scale across countries with substantially different population sizes.

Multivariate deterministic sensitivity analyses were conducted to assess uncertainty in projected procurement volumes arising from variation in coverage and wastage assumptions. Low, base-case, and high scenarios were constructed for each selected candidate by jointly varying the assumed coverage rate and wastage rate. For cohort-based infant and adolescent programs, the base-case coverage proxy was derived from country-specific routine immunization performance or program-specific coverage where available, with low and high scenarios set at 85% and 115% of the base value, respectively, capped at 99% for the high scenario. For the annual older-adult program, country-specific adult booster coverage was used as the base-case proxy, with the same proportional adjustment applied. Wastage was assumed to be 10% in the base case, 5% in the low scenario, and 20% in the high scenario. These scenario analyses were used to generate uncertainty ranges around the regional demand forecasts. All analyses were conducted using Stata 18.

## Results

### Landscape analysis for existing immunization schedules

Landscape analysis outcomes show substantial programmatic alignment across ASEAN childhood immunization schedules, particularly for vaccines delivered through routine birth- or infant-cohort platforms (see Supplementary Table 1 for full details). Birth-dose vaccines, DTP-containing combination vaccines, polio vaccines, and measles- or rubella-containing vaccines were widely included across national schedules, indicating recurring and predictable demand anchored to routine childhood immunization programs. Several newer or program-expansion vaccines were also present in multiple countries, although their implementation status, timing, formulation, or delivery approach differed according to national policy context and stage of introduction.

Adult vaccination schedules were less standardized than childhood schedules and were more often defined by age, pregnancy, occupation, travel, or clinical risk. Influenza was the most consistently included adult vaccine, while other adult vaccines were generally used for selected risk groups or specific indications. Overall, the landscape analysis documented both areas of regional alignment and remaining programmatic heterogeneity, providing the schedule-based evidence needed to inform the subsequent pooled-procurement feasibility assessment without pre-empting the vaccine prioritization results.

### Feasibility assessment for pooled procurement in ASEAN

Because the objective of the framework was to identify vaccines most suitable for regional pooled procurement rather than those most widely used in national immunization programs, greater emphasis was placed on procurement-related attributes. Figure 1 summarizes pooled-procurement suitability scores across the five indicators and shows that the highest composite scores were concentrated among vaccines combining broad programmatic relevance, predictable demand, relatively high procurement value, and potential supply-security or market-shaping benefits (see Supplementary Table 2 for full details). PCV, HPV vaccine, pentavalent/hexavalent DTP-containing combination vaccines, and seasonal influenza vaccine ranked as the most suitable candidates for ASEAN pooled procurement, whereas long-established lower-cost EPI vaccines and geographically targeted or outbreak-related vaccines received lower composite scores, suggesting more limited incremental benefit from regional pooled purchasing.

**Figure 1.**
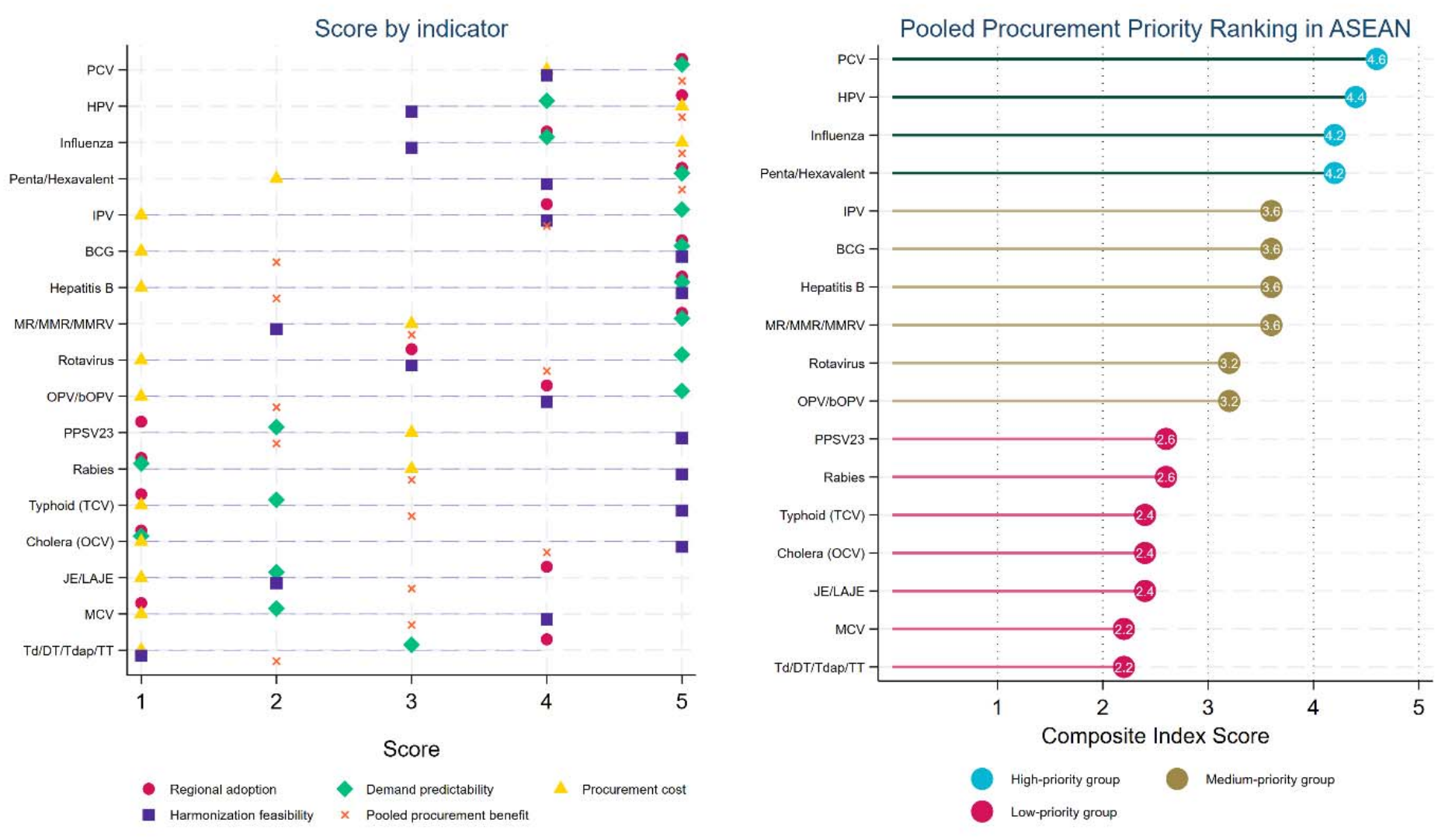
Scoring indicators and composite index for priority ranking. The subplot on the left shows individual scores for the five attributes by vaccine type, while the subplot on the right shows the overall composite score for each vaccine type. Full details are provided in Supplementary Table 2.

The four highest-ranking vaccines represented distinct procurement opportunities. PCV and HPV vaccine were prioritized because of their higher unit costs, expanding or ongoing regional use, and potential affordability gains from coordinated price negotiation. Pentavalent/hexavalent DTP-containing combination vaccines were prioritized because they are widely used in routine infant schedules and generate predictable birth-cohort-based demand, although product formulation differences may require careful specification. Seasonal influenza vaccine differed from the cohort-based candidates because implementation is more heterogeneous across adult and risk groups, but recurring annual use across multiple ASEAN countries supported its inclusion as a candidate for vaccine-specific pooled procurement. Together, these findings suggest that ASEAN pooled procurement should be designed as a set of vaccine-specific procurement models rather than a single uniform mechanism, with each model tailored to the candidate’s demand profile, price variation, schedule harmonization needs and implementation pathway.

### Variation in procurement costs in ASEAN

Focusing on the high-priority vaccines for pooled procurement identified in the preceding feasibility assessment—PCV, HPV vaccine, pentavalent/hexavalent DTP-containing combination vaccines, and seasonal influenza vaccine—ASEAN member states purchase vaccines through a highly fragmented dual-track system determined primarily by each nation’s economic classification and divided into UNICEF-supported pooled procurement and independent self-procurement^24,25^. While lower-income countries (LICs) rely on UNICEF pooled procurement (often co-financed by Gavi, the Vaccine Alliance) to access discounted prices, higher-Income Countries typically utilize self-procurement, buying directly from pharmaceutical manufacturers. Middle-income countries (MICs) such as the Philippines and Vietnam often use a mixed model. While they can self-procure, many MICs leverage UNICEF Procurement Services to take advantage of economies of scale, long-term supply visibility, and lower negotiated prices. UNICEF Procurement Services may not always be preferred by non-LICs because manufacturers often apply higher price tiers.

Figure 2 further illustrates the substantial variation in reported vaccine procurement prices across WHO South-East Asia Region (SEAR) and Western Pacific Region (WPR) countries, consistent with the fragmented dual-track procurement system described above^19^. Price ranges were widest for newer or higher-value vaccines, particularly PCV, HPV, and seasonal influenza vaccine, indicating that countries may face substantially different prices depending on economic classification, procurement channel, supplier arrangements, product formulation, and eligibility for UNICEF-supported pooled procurement or independent self-procurement. In general, lower- and middle-income countries (LMICs) appeared to benefit from lower reported prices where UNICEF-supported procurement or donor-linked mechanisms were available, whereas higher-income countries (HICs) more often faced higher and more variable prices through self-procurement or direct manufacturer negotiations. However, the observed price ranges among LMICs were still variable despite being lower overall than those reported for HICs, indicating that pooled procurement could also benefit LMICs by improving price predictability, reducing residual price dispersion, and strengthening access to more transparent benchmark prices. This LMIC–HIC contrast was most evident for higher-value vaccines, suggesting that pooled procurement could help reduce price dispersion and improve price transparency for countries currently purchasing outside subsidized or pooled channels. These patterns support the scoring framework by showing that vaccines with higher and more variable unit prices may offer greater potential value from ASEAN pooled procurement through improved price transparency, stronger bargaining power, and more predictable regional demand aggregation.

**Figure 2.**
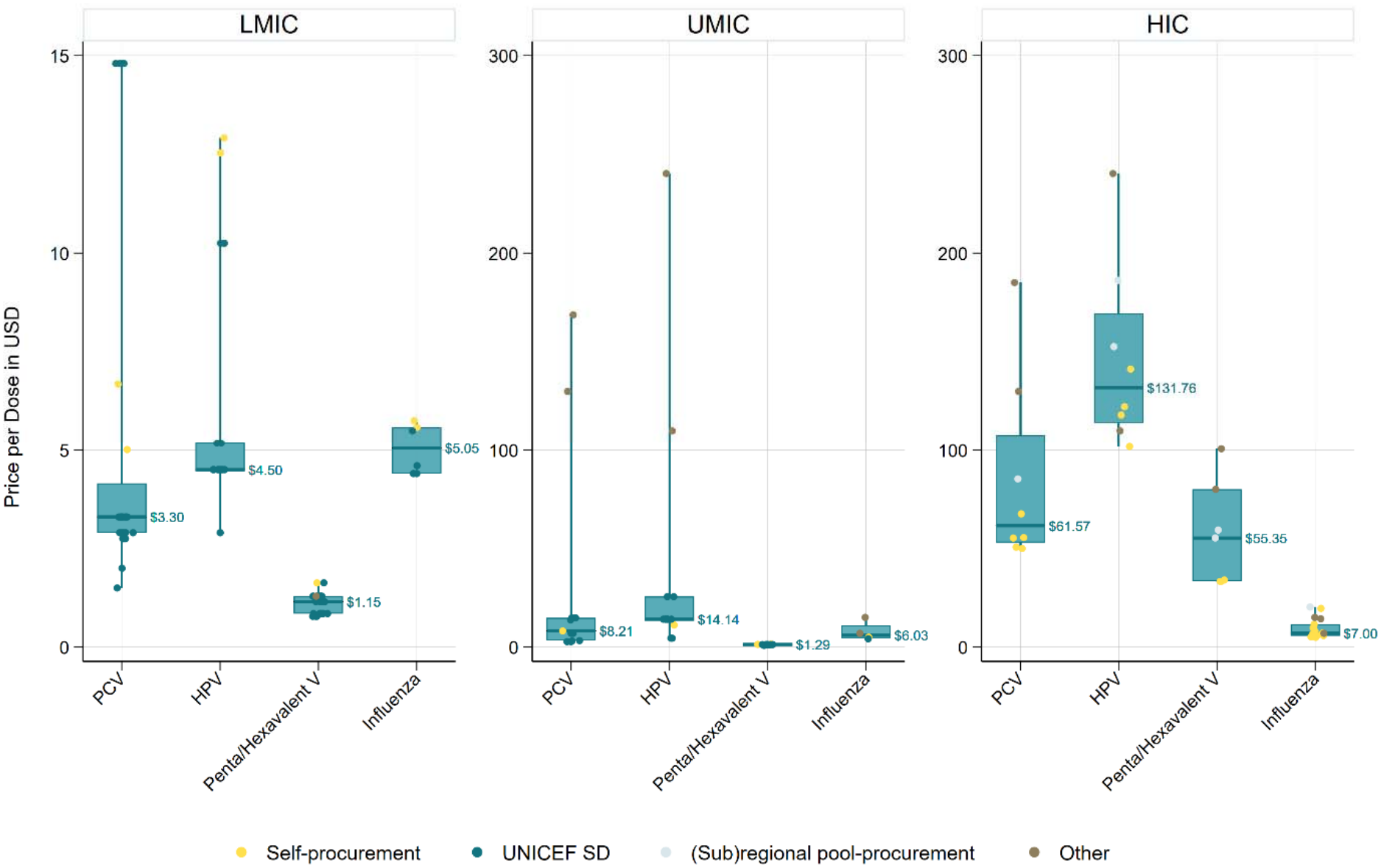
Variability in procurement costs for vaccines. A range of prices per dose is shown from 2023 to 2024 in WHO South-East Asia Region (SEAR) and Western Pacific Region (WPR) reflecting the geographical locations of all ASEAN member states (see Supplementary Table 2 for more details). The box represents the interquartile range (25^th^ to 75^th^ percentiles), and the horizontal line in each box indicates the median.

### Vaccine demand forecast for pooled procurement

Demand forecasts focused on the high-priority vaccines for pooled procurement identified in the feasibility assessment. Table 2 shows that the demand forecasts were anchored to standardized and comparable target cohorts across countries, allowing pooled procurement volumes to be estimated despite differences in national schedules and delivery strategies. Infant-targeted vaccines were forecast using annual birth-cohort denominators and three-dose series (or 2+1 dose series) assumptions, while adolescent demand was estimated using a female school-age cohort with routine and catch-up modules. The annual adult forecast was based on a core older-adult cohort, reflecting the most consistently identifiable age-based target group across ASEAN schedules. These assumptions translated heterogeneous country programs into common regional demand units, enabling comparison of procurement volumes across vaccine candidates while preserving country-specific variation in coverage proxies and eligible population size.

**Table 2.**
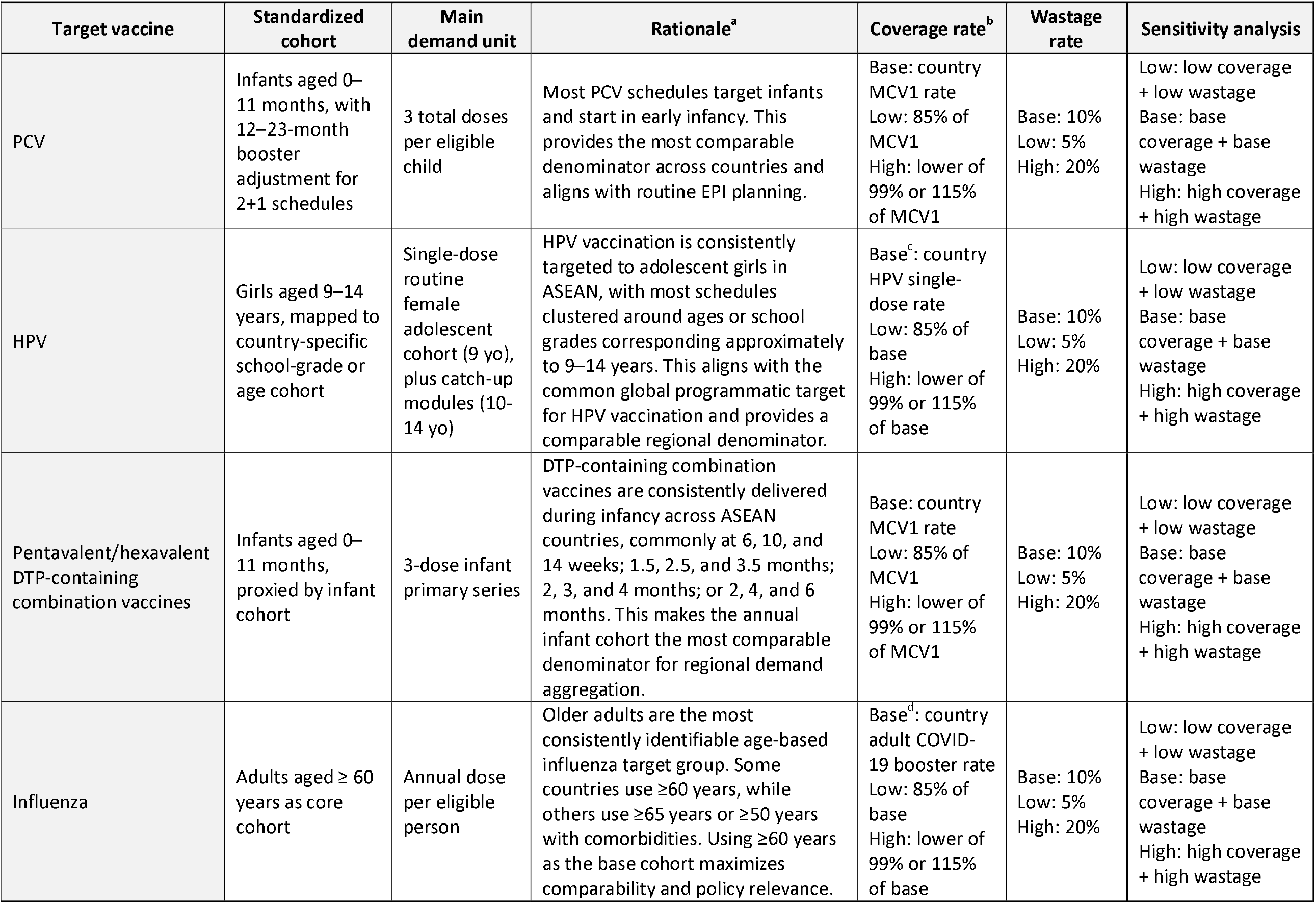
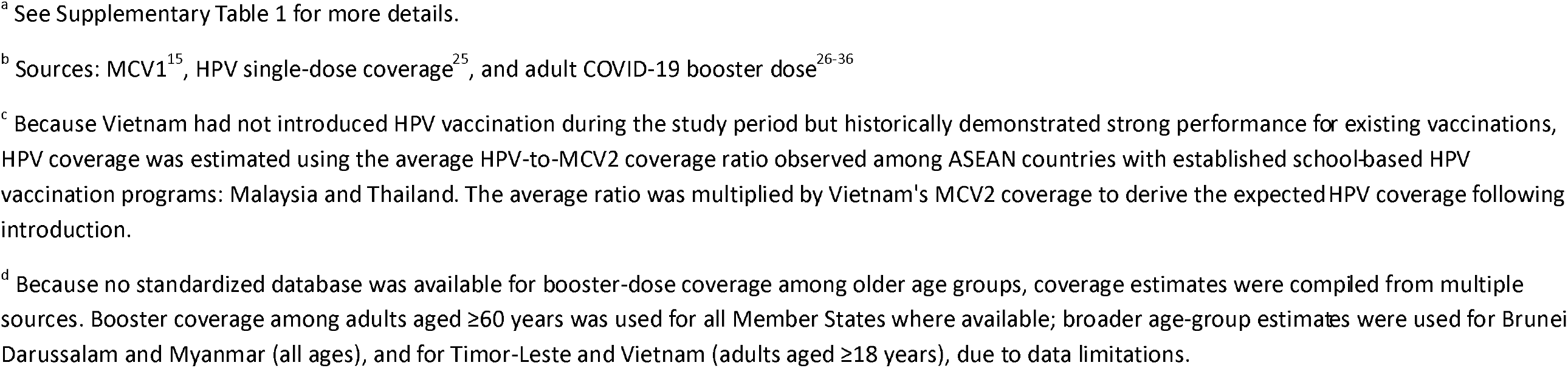
Vaccine demand forecast inputs.

Figure 3 shows substantial differences in the absolute number of doses that would need to be procured under a regional pooled procurement mechanism. Under the base-case scenario, projected demand in the first forecast year (2028) was 17.4 (14.1–21.2) million doses for PCV routine vaccination without booster, 46.9 (38.0–58.8) million doses for one-time HPV catch-up vaccination, 8.5 (6.9–10.7) million doses for routine HPV vaccination, 26.1 (21.2–31.9) million doses for routine pentavalent/hexavalent vaccination, and 37.4 (30.3–46.8) million doses for routine influenza vaccination, where values in parentheses indicate the lower and upper bounds from the sensitivity analyses. By year 5 (2032), cumulative base-case demand reached 86.6 (70.3–105.8) million doses for PCV routine vaccination, plus an additional 34.7 (28.1–42.6) million doses for PCV booster vaccination. Cumulative base-case demand also reached 41.2 (33.4–51.5) million doses for routine HPV vaccination, in addition to the 46.9 million catch-up doses required only in year 1; 129.9 (105.4–158.6) million doses for pentavalent/hexavalent routine vaccination; and 199.6 (162.0–250.2) million doses for influenza routine vaccination. The gap between lower and upper bounds was most pronounced for high-volume recurring programs, particularly influenza vaccination and pentavalent/hexavalent routine vaccination by year 5, reflecting their larger eligible cohorts and cumulative annual demand. In contrast, lower–upper differences were smaller in absolute terms for routine HPV vaccination and PCV booster vaccination, although these ranges remain operationally important for planning adolescent and booster-dose procurement. These results indicate that pooled procurement would need to accommodate both large recurring annual demand, particularly for infant and older-adult programs, and time-limited surge demand associated with catch-up implementation.

**Figure 3.**
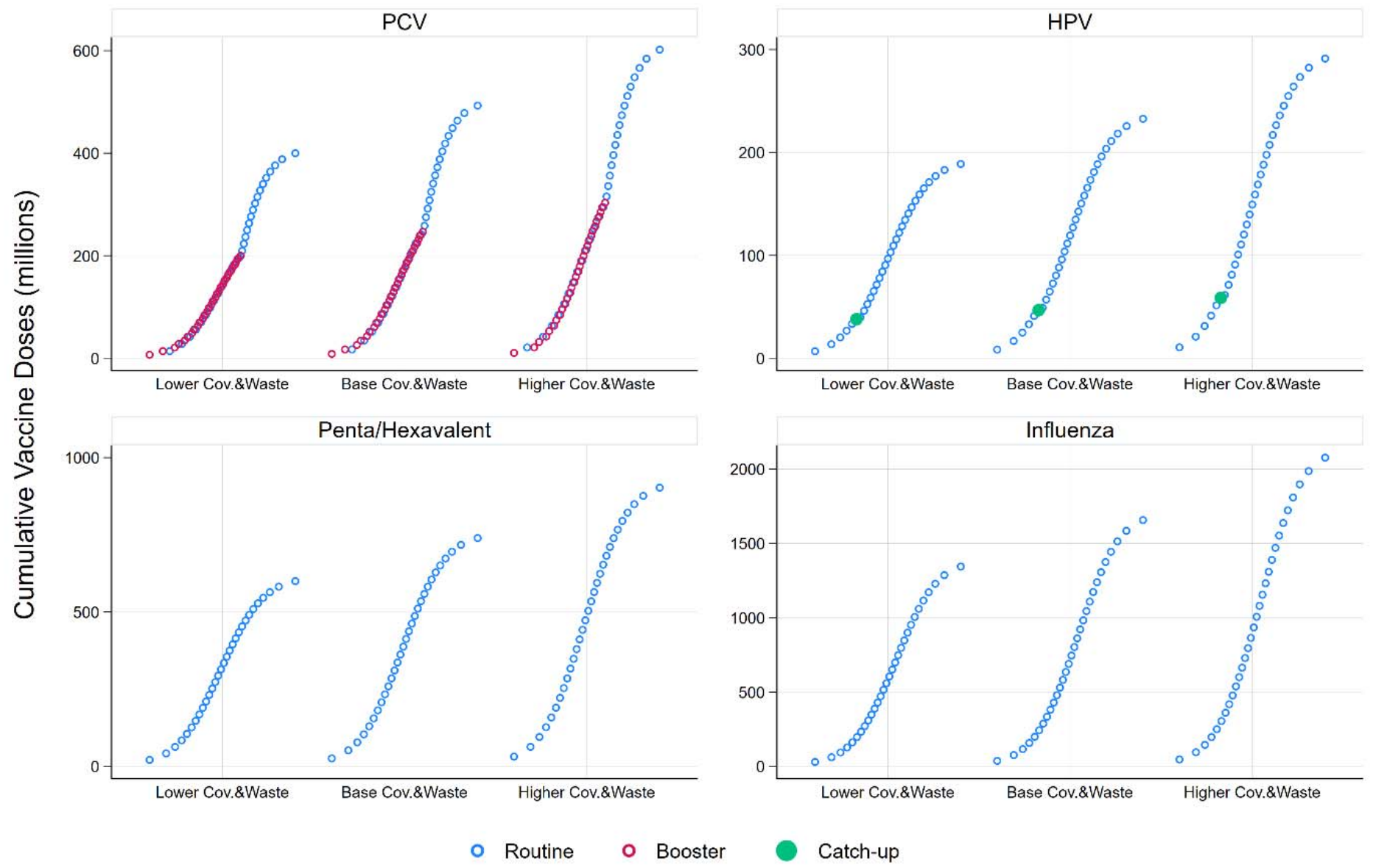
Cumulative number of vaccine doses forecasted for ASEAN. PCV booster vaccination and one-time HPV catch-up vaccination were included in addition to routine vaccination. The lower bound was estimated using the low-coverage and low-wastage scenario, whereas the upper bound was estimated using the high-coverage and high-wastage scenario.

Figure 4 provides a relative operational perspective by standardizing forecasted doses to the total population size. For PCV and pentavalent/hexavalent vaccines, the overall healthcare demand appeared broadly similar across three country groupings: Brunei Darussalam, Indonesia, Lao PDR, Myanmar, Malaysia, the Philippines, and Vietnam; Cambodia and Timor-Leste; and Singapore and Thailand. This pattern suggests that, after accounting for population size, countries with different absolute market volumes may face similar relative procurement and delivery intensity for infant cohort-based vaccines. In contrast, the pattern differed for influenza vaccination targeting older adults, with similar relative demand observed among Brunei Darussalam, Cambodia, Malaysia, Thailand, and Vietnam; among Indonesia, Lao PDR, Myanmar, the Philippines, and Timor-Leste; and separately in Singapore. These differences reflect the influence of population age structure and adult coverage assumptions on annual demand planning, underscoring the need for vaccine-specific forecasting models rather than a single pooled procurement denominator across all candidates.

**Figure 4.**
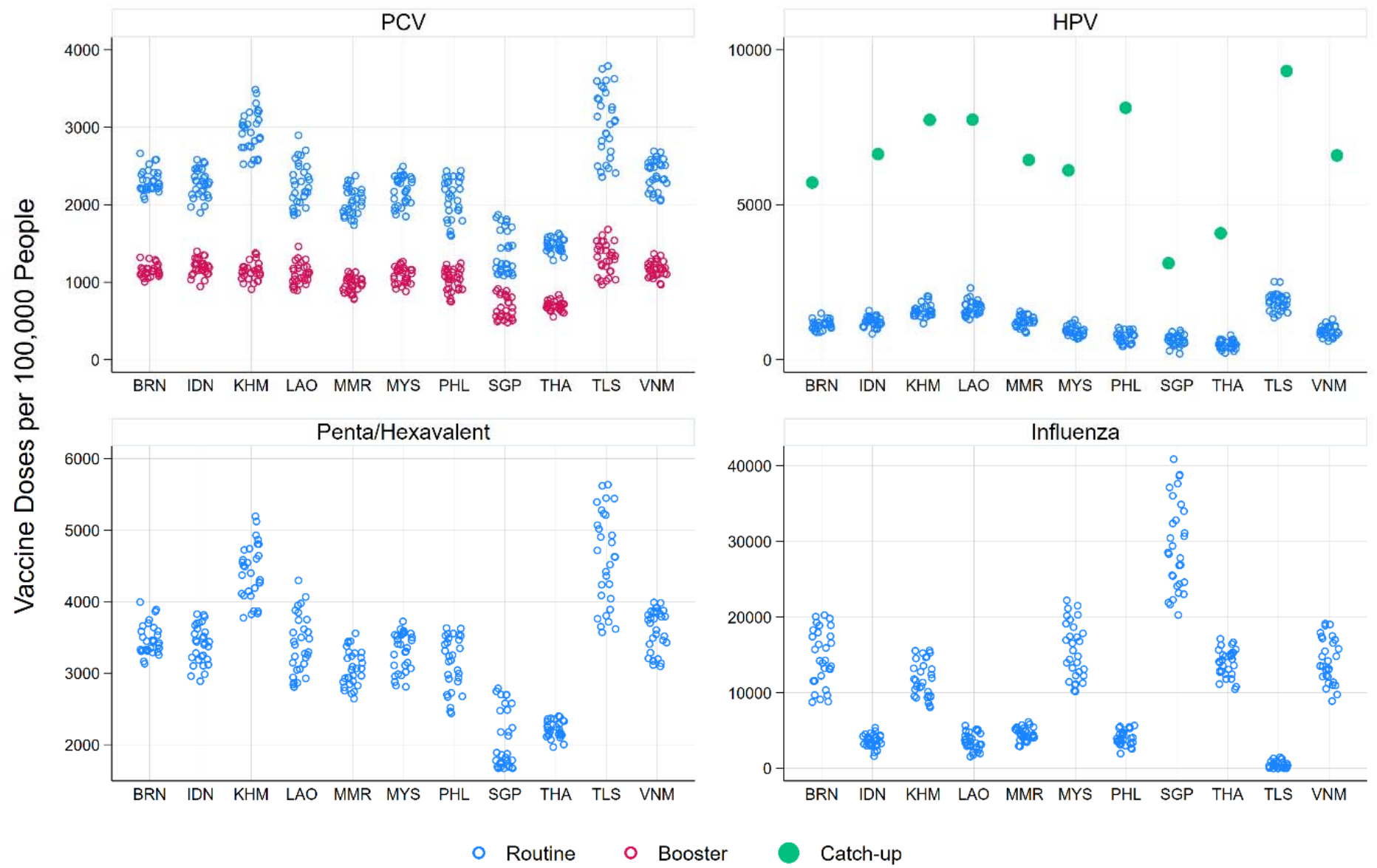
Estimated vaccine doses per 100,000 people. Scatter points represent annual vaccine demand forecasts per 100,000 people by vaccination strategy across ASEAN Member States.

## Discussion

This study assessed the feasibility and potential value of regional pooled vaccine procurement in ASEAN by integrating four linked components: schedule-based landscape analysis, a quantitative pooled-procurement suitability scoring framework, procurement price comparison, and long-term demand forecasting. Together, these analyses indicate that pooled procurement is most feasible when candidate vaccines combine broad regional relevance, predictable recurring demand, meaningful procurement value, and clear opportunities to improve affordability, price transparency, and supply security. The findings also suggest that ASEAN pooled procurement would require vaccine-specific approaches rather than a single uniform model, reflecting differences in national schedules, procurement systems, financing arrangements, and implementation capacity across Member States.

Harmonizing vaccine procurement across ASEAN would face several practical and institutional barriers. Countries differ in vaccine products and formulations, including whole-cell versus acellular pertussis-containing products, pentavalent versus hexavalent combinations, OPV- versus IPV-containing schedules, and different PCV or rotavirus products. These differences complicate agreement on product specifications, interchangeability, regulatory requirements, and clinical preferences. In addition, ASEAN countries vary substantially in income level, health budgets, donor support, and fiscal space for immunization, creating differences in ability to pay and willingness to commit to long-term purchase volumes. Regulatory and registration differences, including licensing timelines, labeling requirements, product dossiers, pharmacovigilance systems, and import procedures, may further delay regional procurement. Diverse procurement laws, tendering procedures, contract terms, currency requirements, and accountability mechanisms also make it difficult to establish a shared purchasing platform. Finally, uneven cold-chain and delivery capacity, limited supplier markets, periodic vaccine shortages, and concerns about procurement autonomy highlight the importance of addressing both technical and political barriers before pooled procurement can be scaled across the region.

These challenges suggest that ASEAN should avoid a single, rigid pooled procurement model and instead pursue a phased, flexible, and vaccine-specific approach. A product-specific framework could define minimum quality, safety, and performance standards while allowing countries to select from multiple WHO-prequalified or equivalent products. A regional procurement secretariat or coordination unit could support demand consolidation, tender preparation, supplier engagement, price benchmarking, and contract monitoring without replacing national procurement authorities. Tiered participation options—such as joint price negotiation, optional joint tendering, shared framework agreements, or full pooled purchasing—could allow countries to join progressively according to readiness and policy preference. Regulatory reliance mechanisms, mutual recognition pathways, and joint review processes could reduce delays, while multi-supplier framework agreements, buffer stocks, and contingency plans could improve supply resilience. Transparent cost-sharing rules and financing support would be essential to manage differences in ability to pay, and targeted technical assistance could strengthen cold-chain and logistics readiness. Sustained policy dialogue, transparent sharing of procurement data, joint market assessments, and pilot procurement for selected vaccines could build trust, demonstrate early value, and pave the way for broader regional harmonization over time.

This analysis has several limitations. First, country-specific coverage proxies were required for several vaccines because standardized, vaccine-specific coverage data were not consistently available across ASEAN Member States. The choice of proxy may therefore be partly subjective and may not fully reflect actual uptake for each vaccine or target population. Second, wastage assumptions were applied uniformly across countries and vaccines, although actual wastage may vary by vial presentation, session size, procurement channel, cold-chain performance, and delivery strategy. To address uncertainty in these assumptions, sensitivity analyses were conducted by varying both coverage and wastage parameters across low, base-case, and high scenarios. Third, although standardized vaccination schemes and target cohorts were used to support regional comparability and pooled-demand forecasting, country-specific policy context, schedule design, eligibility criteria, delivery platforms, financing arrangements, and implementation readiness may differ substantially. As a result, the standardized schemes should be interpreted as analytical assumptions for regional forecasting rather than prescriptive recommendations for national immunization policy. In other words, some vaccines may become more feasible for pooled procurement if there is future regional prioritization on security (i.e., outbreak vaccines), or if demand expectations change because of evolving or increased burden information.

Despite these limitations, this analysis provides a structured and transparent basis for considering ASEAN pooled vaccine procurement by integrating immunization schedule mapping, procurement suitability scoring, price variation, and long-term demand forecasting within a single regional framework. By translating heterogeneous national schedules into comparable procurement-relevant indicators, the study identifies practical entry points for regional collaboration and highlights how vaccine-specific pooled procurement models could support affordability, price transparency, demand predictability, and supply security. Future work should build on this framework by incorporating country-validated program data, product preferences, procurement timelines, willingness-to-participate assessments, and budget-impact analyses to refine implementation options. Additional analyses using updated schedule, price, and coverage information would further improve comparability across countries and support more precise estimation of procurement volumes, potential affordability gains, and operational requirements for ASEAN pooled procurement.

## Data Availability

All data used in this study were obtained from publicly available sources.

## Data availability statement

All data used in this study were obtained from publicly available sources. The sources are provided in the Methods, Supplementary Information and references. Data underlying the figures and analyses are available in Supplementary Information.

## Code availability statement

The underlying code for this study is available at https://github.com/ivi-wg/ASEAN-vaccine-pooled-procurement.

## Acknowledgement

The International Vaccine Institute gratefully acknowledges the partnership and financial contributions provided by the governments of the Republic of Korea, Sweden, Austria, Finland, India, Thailand, and the Philippines.

## Author contributions

JSL conceptualized the study, carried out the analysis, and drafted the manuscript; SG extracted data and information; FM, JHK, and IKY provided the scientific support; All authors read and approved the manuscript for submission.

## References

1 Prakash, A. et al. Pooling resources for better health: Exploring pooled procurement for health technologies globally and potential application in Asia. SSM-Health Systems, 100103 (2025).

2 Dubois, P., Lefouili, Y. & Straub, S. Pooled procurement of drugs in low and middle income countries. European Economic Review 132, 103655 (2021).

3 Parmaksiz, K., Pisani, E., Bal, R. & Kok, M. O. A systematic review of pooled procurement of medicines and vaccines: identifying elements of success. Global Health 18, 59 (2022). 10.1186/s12992-022-00847-z

4 Abou-Nader, A., Heffelfinger, J. D., Amarasinghe, A. & Nelson, E. A. S. Assessing perceptions of establishing a vaccine pooled procurement mechanism for the Western Pacific Region. PLOS Glob Public Health 2, e0000801 (2022). 10.1371/journal.pgph.0000801

5 Gianfredi, V. et al. Vaccine Procurement: A Conceptual Framework Based on Literature Review. Vaccines (Basel) 9 (2021). 10.3390/vaccines9121434

6 Hussain, R., Bukhari, N. I ., Ur Rehman, A., Hassali, M. A. & Babar, Z. U. Vaccine Prices: A Systematic Review of Literature. Vaccines (Basel) 8 (2020). 10.3390/vaccines8040629

7 Secretariat, A. Regional Strategic and Action Plan for ASEAN Vaccine Security and Self-Reliance (AVSSR) 2021–2025. (ASEAN, Jakarta, 2021).

8 Secretariat, A. ASEAN Vaccine Capacity Survey Assessment Report. (ASEAN, Jakarta, 2025).

9 Schäferhoff, M. et al. Investing in Vaccine Security in the ASEAN Region. Health (2024).

10 World Health Organization. Vaccines and immunization in the South-East Asia Region, < https://www.who.int/southeastasia/health-topics/vaccines-and-immunization#tab=tab_1> (2025).

11 World Health Organization. WHO Immunization Data Portal: South-East Asia Region, < https://immunizationdata.who.int/dashboard/regions/south-east-asia-region> (2025).

12 Gavi, t. V. A. ASEAN health ministers pledge boldly to boost immunization in the region, < https://www.gavi.org/news/media-room/asean-health-ministers-pledge-boldly-boost-immunization-region> (2024).

13 Institute, I. V. ASEAN Vaccine Security and Self-Reliance: equitable access to quality vaccines on an affordable and timely basis, <https://www.ivi.int/asean-vaccine-security-and-self-reliance-avssr-equitable-access-to-quality-vaccines-on-an-affordable-and-timely-basis/> (2024).

14 Organization, P. A. H. Regional Revolving Funds: pooled procurement mechanisms for vaccines, medicines, and health technologies, 2025).

15 World Health Organization. WHO Immunization Data Portal: Vaccination Coverage, < https://immunizationdata.who.int/global?topic=&location=> (2025).

16 UN ICEF. UN ICEF June 2026 product menu, <https://www.unicef.org/supply/media/25691/file/Product-Menu-All-Vaccines-June-2026.pdf> (2026).

17 UN ICEF. Japanese Encephalitis prices, < https://www.unicef.org/supply/media/16141/file/Japanese-encephalitis-prices-28022025.pdf> (2025).

18 Zhang, X., Chen, S., Zhu, K. & Tang, S. Financing the introduction of new vaccines to the national immunisation programme in China: challenges and options for action. BMJ Glob Health 10 (2025). 10.1136/bmjgh-2024-017970

19 World Health Organization. M I4A Vaccine Purchase Database, < https://www.who.int/teams/immunization-vaccines-and-biologicals/vaccine-access/mi4a/mi4a-vaccine-purchase-data> (2025).

20 UN ICEF. Typhoid conjugate vaccine (TCV) price data, < https://www.unicef.org/supply/documents/typhoid-conjugate-vaccine-tcv-price-data> (2026).

21 Gavi, t. V. A. Market shaping roadmaps, < https://www.gavi.org/our-work/market-shaping/roadmaps> (2026).

22 Gavi, t. V. A. We shape vaccine markets, < https://www.gavi.org/our-work/market-shaping> (2026).

23 Keller, J. M. Gavi’s Role in Market Shaping and Procurement: Progress, Challenges, and Recommendations for an Evolving Approach. (Center for Global Development, 2019).

24 Division, U. N. D. o. E. a. S. A. P. (United Nations Department of Economic and Social Affairs Population Division, 2024).

25 World Health Organization. Human Papillomavirus (HPV) vaccination coverage, <https://immunizationdata.who.int/global/wiise-detail-page/human-papillomavirus-(hpv)-vaccination-coverage?ANTIGEN=PRHPV1_F+PRHPVC_F&YEAR=&CODE=> (2026).

26 Bernama. COV ID: Deaths of unvaccinated seniors, highest booster dose – DG Health, < https://www.melakahariini.my/covid-kematian-warga-emas-belum-vaksinasi-dos-penggalak-paling-tinggi-kp-kesihatan/> (2022).

27 Kementerian Kesehatan Republik Indonesia. Cakupan Vaksinasi COV ID-19 Capai 400, 5 Juta Dosis, <https://kemkes.go.id/id/cakupan-vaksinasi-covid-19-capai-4005-juta-dosis?utm_source> (2022).

28 Ong, Y. K. Opening Remarks by Minister for Health Mr Ong Ye Kung at COV ID-19 Multi-Ministry Taskforce Press Conference on 5 January 2022, <https://www.moh.gov.sg/newsroom/opening-remarks-by-minister-for-health-mr-ong-ye-kung-at-covid-19-multi-ministry-taskforce-press-conference-on-5-january-2022/> (2022).

29 World Health Organization. Coronavirus disease 2019 (COV ID-19): Thailand Situation Update No. 198. Report No. 198, (World Health Organization Country Office for Thailand, 2021).

30 World Health Organization. Philippines Coronavirus Disease 2019 (COV ID-19) Situation Report #107. Report No. 107, (World Health Organization Philippines, 2022).

31 World Health Organization. Coronavirus Disease 2019 (COV ID-19) Situation Report #91: Viet Nam. Report No. 91, (World Health Organization Viet Nam, 2022).

32 World Health Organization. Brunei Darussalam Coronavirus Disease 2019 (COV ID-19) Situation Report. (World Health Organization Representative Office for Malaysia, Brunei Darussalam and Singapore, 2022).

33 World Health Organization. Coronavirus Disease 2019 (COV ID-19): Situation Report – 145, Timor-Leste. Report No. 145, (World Health Organization Country Office for Timor-Leste, 2022).

34 World Health Organization. Reducing the health and socioeconomic impact of COV ID-19 in Cambodia through subnational preparedness and vaccination, < https://www.who.int/about/accountability/results/who-results-report-2020-mtr/country-story/2022/reducing-the-health-and-socioeconomic-impact-of-covid-19-in-cambodia-through-subnational-preparedness-and-vaccination> (2023).

35 World Health Organization. 39, 000 protected against COV ID-19 ahead of National Games, <https://www.who.int/westernpacific/newsroom/feature-stories/item/39-000-protected-against-covid-19-ahead-of-national-games?utm_source> (2023).

36 World Health Organization. Public Health Situation Analysis (PHSA) - Myanmar, August 2023. (World Health Organization Regional Office for South-East Asia / World Health Organization Country Office for Myanmar, 2023).

